# Integrating Multi-Modal Data with Large Language Model (LLM) and Retrieval-Augmented Generation (RAG) for Clinical Decision Support

**DOI:** 10.64898/2026.12.15.26370449

**Authors:** Kounen Fathima, Haider Ali, Abdul Rehman Khalid, Hee Cheol Kim

## Abstract

Integrating multimodal data, such as electronic health records (EHR), text, time series, and medical imaging, transforms modern healthcare by delivering data-driven insights to clinicians. This paper presents an advanced Clinical Decision Support System (CDSS) leveraging the Machine Learning models, Large Language Models (LLMs), and Retrieval-Augmented Generation (RAG) methodologies through LangChain framework for real-time, evidence-based support. The system employs specialized pipelines to address patient-specific queries based on the MIMIC-IV dataset, incorporating demographics, clinical notes, and predictions from XGBoost models trained on multimodal embeddings from the HAIM subset. These models achieved strong performance, with an AUC of 0.95 for 48-hour mortality prediction, 0.93 for hospital readmission, and higher accuracies for key disease diagnoses. Length of stay predictions showed well-calibrated outputs with strong alignment between actual and predicted values. Enhanced by an RAG pipeline, the LLM dynamically retrieves data from the demographics and clinical notes pipelines which are in turn connected to a GraphDB for faster retrieval based on the HAIM IDs from the subset. It also retrieves relevant case studies and medical literature for patients based on the predicted disease label with the use of API-based retrieval to access the latest evidence-backed studies, while robust ranking ensures accurate, contextually relevant insights. The LLM also generates precise responses to general medical queries, drawing from domain-specific literature. This CDSS delivers a comprehensive solution for personalized and general clinical inquiries by integrating predictive accuracy with robust retrieval capabilities. Its potential to enhance patient outcomes and streamline workflows highlights the transformative power of AI in healthcare.

## 1 Introduction

### 1.1 Background and Motivation

Recent advances in artificial intelligence (AI) and machine learning (ML) have transformed healthcare, with Clinical Decision Support Systems (CDSS) emerging as critical tools for improving clinical decision-making and patient outcomes [1]. CDSS combines patient-specific data with evidence-based clinical guidelines to deliver real-time, actionable guidance via reminders, alerts, and integrated recommendations in Electronic Health Records (EHR) [1]. These systems are critical for a variety of medical functions, including emergency triage, accurate diagnoses, drug administration, and ICU operations [1].

The integration of Large Language Models (LLMs), such as GPT and Llama, has significantly improved the overall functionality of CDSS. LLMs can evaluate the patient’s clinical notes by leveraging natural language processing (NLP) capabilities. In response, it becomes easier to create a contextually relevant and evidence-based CDSS system [2]. More specifically, the current LLMs rely on Transformer architecture [3] and are trained on large amounts of datasets. They can be fine-tuned to more specific data after they are trained to perform various tasks like translation, text generation, question answering, and summarization [4]. They excel academically and, on average, do well on tasks in many domains, such as passing medical licensing exams and performing better on some assessments than medical students [5]. This shows that they have the capacity to be used in assisting while making advanced decisions in the healthcare fraternity. However, there are constraints, which include biases, hallucinations, and imprecisions in the generated outputs, needing careful implementation and validation in healthcare contexts [6] [7].

Retrieval-augmented generation (RAG) has emerged as a possible answer to these issues. RAG adds an additional step of external search during the generative process, which allows LLMs to search external databases for clinical guidelines, case studies, or literature. This approach helps to make sure that the predictions and recommendations that are made are not only correct but also backed up by reliable sources, which makes the CDSS more reliable and robust in critical healthcare situations [8]. In addition, frameworks like LangChain help integrate LLMs into CDSS and create modular work in various tasks, including disease diagnosis, patient management, and resource allocation [8].

CDSS can be categorized into knowledge-based, alerting, diagnostic, therapy planning, and predictive systems [1]. Knowledge-based systems use clinical guidelines to generate recommendations, whereas alert systems recognize existing potential risks or mistakes in real-time. Diagnostic CDSS helps in the identification of diseases with the use of data analytics that are complex, while the predictive ones use statistical models to estimate a certain event such as readmission or mortality. These capabilities have been expanded by the integration of AI and NLP to allow CDSS to analyze clinical notes and radiology images and identify patterns from large-scale dataset [1]. In addition, EHRs play a foundational role in CDSS, serving as repositories for patient data, such as medical histories, laboratory results, medications, and diagnoses. The integration of EHRs with advanced AI techniques, particularly deep learning, has enabled predictive modeling and secondary analyses for applications such as disease progression and mortality prediction [6].

### 1.2 Research Hypothesis

This study aims to develop a next-generation Clinical Decision Support System (CDSS) using the MIMIC-IV dataset, which comprises both structured data (e.g., patient demographics) and unstructured data (e.g., radiology images and clinical notes). Our system leverages multimodal embeddings from [9] to drive an XGBoost model for key EHR tasks (48-hour mortality, length-of-stay, readmission, and disease diagnosis), and augments these predictions via Retrieval-Augmented Generation (RAG) over PubMed for evidence-based recommendations, while a graph database (Neo4j) provides access to structured patient context. We hypothesize that integrating an on-premise Large Language Model (LLM) via RAG into this multimodal XGBoost pipeline will significantly enhance the interpretability and clinical relevance of its outputs—thereby reducing clinician cognitive burden—relative to a standalone XGBoost model. By explicitly testing this hypothesis, we move beyond system integration toward a scientific evaluation of LLM-driven decision support in real-world clinical workflows.

## 2 Related Works

In the early development of clinical informatics, clinical decision support (CDS) systems were among the first computer-based applications in healthcare, designed to enhance clinical decision-making by integrating patient data with evidence-based guidelines and predictive analytics [10] [11]. CDSS have become valuable tools in present-day healthcare because of their rapid advancement, which helps physicians make better judgments, improve patient care, and lower preventable medical errors. CDSS systems, which are instruments for combining clinical guidelines with patient-specific data, provide customized guidance in the form of alerts, reminders, and integrated suggestions in Electronic Health Records (EHR) [12]. Different research highlights the potential of CDSS to enhance clinical practice by assisting physicians in following evidence-based processes, especially in situations involving complicated decision-making. For instance, a systematic review of 70 randomized controlled trials by Kawamoto et al. found that decision support systems significantly improved clinical practice in 68% of trials [13]. Furthermore, CDSS continues to evolve, demonstrating significant potential for improving patient outcomes [14], reducing healthcare costs, and transforming clinical decision-making [15].

The 2010s saw rapid advancements in AI and machine learning (ML), revolutionizing CDSS. Leveraging large-scale datasets and sophisticated algorithms, AI-driven CDSS delivers highly personalized and precise recommendations [16]. The fusion of AI, ML, and data analytics has been instrumental in advancing predictive analytics and decision support [17]. Additionally, CDSS plays a crucial role in personalized medicine, tailoring treatments based on genetic, environmental, and lifestyle factors [18].

The effective implementation of CDSS depends on several critical design features. In the same review, Kawamoto et al. identified four features that independently predicted success: automatic provision of decision support as part of the clinician workflow, provision of recommendations rather than just assessments, provision of support at the time and location of decision making, and computer-based generation of the support. Of the systems that had all four features, 94% significantly improved clinical practice [13]. Furthermore, additional features such as clinical accountability, performance monitoring with feedback, and patient specific recommendations, also enhance system efficacy by fostering engagement with evidence-based guidelines.

In parallel with CDSS advancements, many changes can be seen in the field of context-aware applications due to frameworks like LangChain and large language models (LLMs) like GPT-3 and GPT-4. For example, LangChain is a famous framework for its open-source, scalable architecture that integrates conversational AI with advanced data processing, making it a good starting point for healthcare applications that need responsive, natural-sounding communication. LangChain also provides conversational memory, which allows an application to retain context across the turns of a dialogue [19]. Similarly, LLMs enhance CDSS by lowering clinician workloads and promoting interdisciplinary collaboration in data-intensive fields through the analysis of complex patient data, the compilation of medical literature, and the automation of administrative tasks [2] [20]. Moreover, domain-specific LLMs like ClinicalBERT [21], BioBERT [22], and MedBERT [23] excel in processing textual EHR data for healthcare applications. The integration of LLMs with deep learning models enhances predictive accuracy by leveraging natural language processing capabilities [24] [25] [26].

CDSS is widely used across critical EHR tasks essential for improving patient care and optimizing hospital resources. The key applications include readmission prediction, length of stay (LOS) estimation, mortality prediction, and disease diagnosis. In high-risk settings, such as intensive care units (ICUs), where unscheduled readmissions can greatly impact the mortality rates and higher medical expenses, readmission prediction in such scenarios can reduce the mortality rate and minimize the medical expenditure. Research leveraging multimodal data has shown great potential in addressing this critical challenge. For instance, Sheetrit et al. combined demographic details, diagnosis histories, and discharge notes to develop a prediction model. Using ClinicalBERT, they achieved an AUROC of 0.7522, surpassing the performance of traditional ICD-9-based models [27]. In the same way, Li et al. used MIMIC-III data to predict 30-day readmissions in Medicare patients, where their LSTM model achieved an AUC of 0.700, surpassing logistic regression baselines. Important predictors included the Charlson Comorbidity Index (CCI) and the length of hospital stay, underscoring the value of time-series data in enhancing prediction accuracy. [28].

Accurately predicting the length of stay (LOS) in hospitals plays a vital role in managing resources and optimizing patient care. Approaches that mostly uses multimodal data, such as time-series information, structured EHR records, and clinical notes, have shown better accuracy. For example, Chen et al. integrated demographic information, clinical notes, lab results, and image data, in result, they achieved an R^2^ of 0.6039 using the MIMIC-IV dataset [29]. Shi et al. used a nomogram model for ICU patients with DKA, achieving AUCs of 0.870 and 0.858 [30]. More research with the help of combining the structured data with network analytics and feature engineering are showed in the study by Hu et al. applied network analytics to construct patient similarity networks, which significantly improved traditional model performance for LOS prediction [31]. At the same time, Jain et al. concentrated on open health data, using machine learning and feature engineering to obtain an R2 of 0.82 for newborns and 0.42 for non-newborns, demonstrating the different predictive accuracy among patient groups [32]. These studies highlight the significance of customized methods for LOS estimate in order to successfully handle a diverse patient characteristics effectively.

Mortality prediction is a vital task for Clinical Decision Support Systems (CDSS), as early warning systems play a key role in spotting those patients who are at high risk. Pang et al. developed models using APS III and LODS scoring, where XGBoost achieved the highest AUC of 0.918, underscoring the strength of ensemble methods for ICU mortality risk assessment [33]. Another study looked into the timing of vasopressin administration for patients with septic shock and it was found that starting vasopressin early significantly lowered the 28-day mortality rate, highlighting how important the timing of treatment can be for improving survival outcomes [34]. The integration of EHR data for diagnosing the disease has proven to be highly valuable, as EHRs contain comprehensive and detailed overview of patient history that supports complex diagnostic tasks. EHR-KnowGen model is one of the example, which leverages the multi-modal data from EHRs to improve diagnostic accuracy, especially for rare conditions. EHR-KnowGen incorporates ICD-9 codes to enrich predictions, achieving a micro F1 score of 0.94 and an accuracy of 0.78 on the MIMIC-III dataset, demonstrating robustness in predicting uncommon diseases [35]. In a related study, Lin et al. focused on stroke risk in coronary artery disease patients, using MIMIC-IV data to train models where Catboost achieved an AUC of 0.831 in the training set and 0.76 in the test set [36].

## 3 Methods

### 3.1 Experimental Setup

For model development and integration, the LangChain framework was employed to manage workflows and pipelines. Additionally, the Ollama setup was used to run a local instance of a Large Language Model (LLM), ensuring secure handling of sensitive patient data without reliance on external servers.

#### 3.1.1 LLM Selection and Capabilities

We selected an on-premise LLM served locally through Ollama both to comply with institutional data-privacy policies and to leverage its full generative functionality—namely, free-text summarization and question-answering—which embedding-only models such as ClinicalBERT cannot provide. In preliminary testing on our RTX 3070Ti GPU (8 GB VRAM), the domain-specific Meditron model answered only basic medical questions and did not reliably return responses for the RAG-prompted pipelines, whereas the general-purpose model served through Ollama did. We therefore used the latter in all pipelines.

#### 3.1.2 LLM Optimization and Prompt Engineering

Rather than fine-tuning the LLM on MIMIC-IV clinical notes, we harness prompt engineering to tailor the pre-trained model to our domain. We craft zero-shot and few-shot templates with explicit chain-of-thought guidance, embedding patient demographics, key laboratory values, and retrieved evidence snippets. This lightweight approach enables the LLM to produce coherent, evidence-anchored clinical summaries without the resource demands of additional training.

#### 3.1.3 Reproducibility and Code Availability

The original pipeline code and tuning logs were lost during a system migration and are not available. The multimodal embeddings used for all prediction tasks are the publicly available HAIM embeddings on PhysioNet [9], and part of the pre-processing followed the published HAIM code. XGBoost hyperparameters were selected by cross-validation; the final values are not available.

### 3.2 Dataset Description

All experiments are conducted on the MIMIC-IV dataset, one of the few publicly available, fully de-identified clinical resources that integrate structured EHR data, free-text clinical notes, time-series signals, and radiology images in a single repository. This choice ensures reproducibility and direct comparison with prior CDSS research. We plan to evaluate generalizability on additional datasets (e.g., eICU) in future work.

The study leveraged multiple datasets, including MIMIC-IV, MIMIC-CXR, and the HAIM multimodal subset. The key components of the data included:

#### MIMIC-IV (v2.0)

A comprehensive dataset covering over 315,000 patients, 454,000 hospital admissions and 76,000 ICU stays, encompassing demographics, vital signs, laboratory results, diagnoses, procedures, medications, and clinical outcomes [37]. Also, the notes related to this dataset are under MIMIC-IV Note [38].

#### MIMIC-CXR

A dataset of over 370,000 chest X-ray images paired with radiology reports [39].

#### HAIM Subset

A curated multimodal subset based on the above datasets which integrates tabular, time-series, textual, and imaging data, consisting of 34,537 samples from 6,485 unique patients [9].

These datasets and the subset were used for all the predictive tasks and the creation of GraphDB for retrieval.

### 3.3 Embedding Creation

Due to technical limitations, the embeddings used in the present study were the predefined ones provided by the HAIM subset, which is available on the PhysioNet website [9]. These embeddings captured all the richness of multi-modality and were fed as is into the downstream machine learning architecture.

The embeddings were made using various techniques, given that the subset encompasses tabular, time-series, text, and image datasets. The demographic data consisted of metadata about the patient, and the time series embeddings were done on lab events, procedure events, and chart events with signal length, maximum, minimum, mean, median, standard deviation, variance, and the number of peaks as features. For textual data which include radiology reports and discharge summaries, ClinicalBERT was used to derive 768-dimensional text embeddings after pre-processing. For the radiology image, DenseNet121 was used to obtain visual embeddings.

### 3.4 Model Training for EHR Prediction Tasks

Some of the pre-processing techniques that were performed were efficient methods of managing missing data and feature selection based on the specific task that was to be predicted. For predictive tasks such as 48h mortality rate, LOS prediction, hospital readmission prediction, and disease diagnosis, XGBoost is used, as it is a gradient boosting algorithm and has high computational efficiency and performance in tasks.

#### Binary Classification

Applied in practice, for example, in the evaluation of mortality risk at 48 hours or predictions of hospital readmission.

#### Regression

Used to determine the duration of hospital stay.

#### Multi-Disease Classification

Used to categorize diseases like pneumonia and cardiomegaly using multimodal embeddings.

For all tasks, the data were split into training (70%) and testing (30%) sets, with splits based on unique patient identifiers so that no patient appeared in both partitions. Hyperparameters for XGBoost were tuned using cross-validation. Class imbalance was handled differently by task: for 48-hour mortality and readmission it was addressed through XGBoost class-weighting parameters, reflecting the predominance of survival cases, while for the multi-disease classification task the Synthetic Minority Over-sampling Technique (SMOTE) was applied to the under-represented disease labels.

### 3.5 Pipelines

#### Demographics Pipeline

This pipeline delivered patient-specific metadata to the LLM and could provide customized responses. The patient’s demographics were collected and stored in a GraphDB (Neo4j) for better querying and managing relationships between the attributes.

#### Clinical Notes Pipeline

This pipeline used retrieval-augmented generation (RAG) to query for clinical notes selected based on the user input. GraphDB was used to manage clinical notes and support efficient extraction and structuring of the information relevant to a patient record.

#### GraphDB (Neo4j) Integration

Patient demographics and clinical notes were stored in Neo4j, a graph database that models data as nodes and relationships rather than relational tables, and were indexed by HAIM ID. This allows the demographics and clinical-notes pipelines to retrieve all of a patient’s records with a single ID-based graph query rather than joins across multiple tables, so that the LLM receives prestructured patient context rather than raw database output.

#### Prediction Pipelines

This pipeline takes the predicted output for the four different EHR tasks, which are 48-hour mortality, hospital readmission, length of stay, and disease diagnosis. part of the code for some tasks was taken from [9], in order to mimic the pre-processing techniques and the usability of the embeddings file. Although these pipelines did not directly interact with GraphDB, predictions were enriched by integrating patient-specific data retrieved from GraphDB, ensuring personalized and context-aware responses.

The working flow of the hybrid-proposed system is described in the flow diagram shown in the Fig 1. This detailed process describes how the queries go through the system by providing the keywords to route them to the right pipelines. Manual keyword routing was preferred over intent detection using sophisticated Natural Language Processing (NLP) or LLM-controlled routing since the former is faster and more effective. These queries were based on IDs to pull out patient-specific details and over-predictions. In total, the system consists of demographics, clinical notes pipelines and the predictive model pipeline which takes in multi-modal data embeddings from the HAIM dataset [9] and performs certain pre-processing depending on the task (such as dimensionality reduction, etc) before forwarding the data to models to predict the outcome.

**Figure 1:**
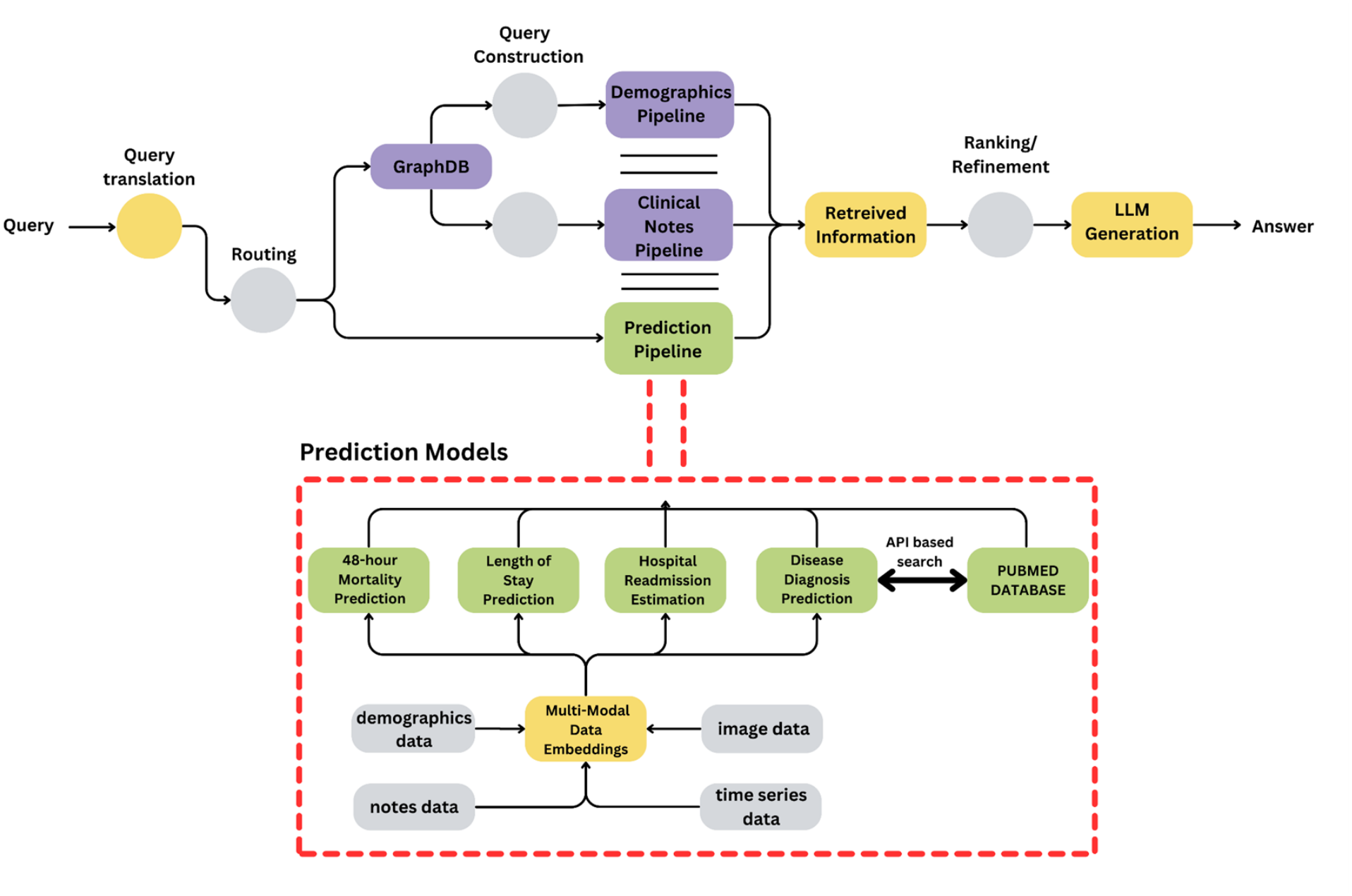
System Architecture -. This figure shows the overall flow of the system when a query is entered. The blocks in the red highlighted area are responsible specifically for various EHR prediction tasks. They are triggered only when there is a query related to those tasks.Whereas, the above two pipelines of demographics and clinical notes are used for context-aware and general queries.

For the predictive tasks, XGBoost models have utilized the above embeddings and then serialized those as pickle files and grafted them onto the framework using modules of LangChain. This architectural structure allows the users to receive also other predictions like the probability of patients’ survival during the first 48 hours after admittance, the length of a stay in the hospital, the likelihood of readmission to the hospital, or probable diseases. According to the predicted disease label, an API-based search brings details like the latest case reports in the PubMed database for clinicians. A locally hosted LLM through Ollama setup takes in a user query and uses retrieved data and the predictive outputs to generate conversational and contextually relevant responses. RAG mechanisms query clinical notes in real time, providing clinicians with comprehensively enriched predictions and GraphDB results.

## 4 Results

Evaluation metrics were carefully selected to assess model performance comprehensively. For classification tasks, metrics such as Accuracy, AUC, F1 Score, Precision, and Recall were employed, with AUC and Recall particularly critical for identifying high-risk cases. For regression tasks like length of stay prediction, metrics including MAE, RMSE, and *R*^2^ were used to quantify prediction accuracy and variability, with RMSE highlighting significant errors. Due to the unavailability of reference text, usage of standard metrics (e.g., BLEU, ROUGE) was not possible, therefore the output from the LLM-based Clinical Decision Support System (CDSS) were manually evaluated for relevance, coherence, and accuracy. These assessments were used to check the quality of the CDSS responses; the error analysis in Section 5.1 reports the results.

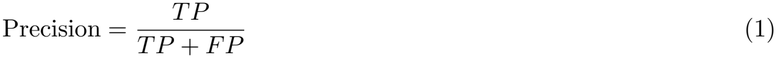

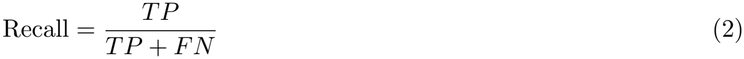

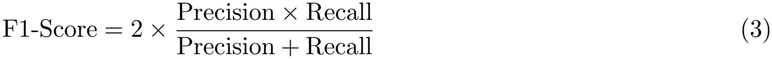

**Where:**

- **TP (True Positive):** Number of correctly predicted positive cases.
- **FP (False Positive):** Number of cases incorrectly predicted as positive.
- **FN (False Negative):** Number of cases incorrectly predicted as negative.

**Table 1:** Results of 48-Hour Mortality and Hospital Readmission Task.

|  | Accuracy | AUC | F1 Score | Precision | Recall |
|---|---|---|---|---|---|
| **48-Hour Mortality** | 0.98 | 0.95 | 0.62 | 0.68 | 0.57 |
| **Readmission Estimation** | 0.86 | 0.93 | 0.83 | 0.85 | 0.81 |

Accuracy, precision, recall and F1 score are computed from the confusion matrices in Fig. 3(e) and (f); precision, recall and F1 score refer to the positive class. AUC is threshold-independent and taken from the ROC curves in Fig. 3(b) and (c).

**Table 2:** Results of Length of Stay Task. MAE and RMSE are reported in hours.

|  | MAE<br>(hours) | RMSE<br>(hours) | *R*<sup>2</sup> |
|---|---|---|---|
| **Length of Stay** | 47.60 | 64.52 | 0.97 |

Fig 3(b) shows the ROC curve for the 48-hour mortality prediction, achieving an Area Under the Curve (AUC) of 0.95, reflecting excellent class discrimination. The confusion matrix at a threshold of 0.55 (Fig 3(e)) recorded 13,048 true negatives, 212 true positives, 98 false positives, and 157 false negatives.

**Figure 2:**
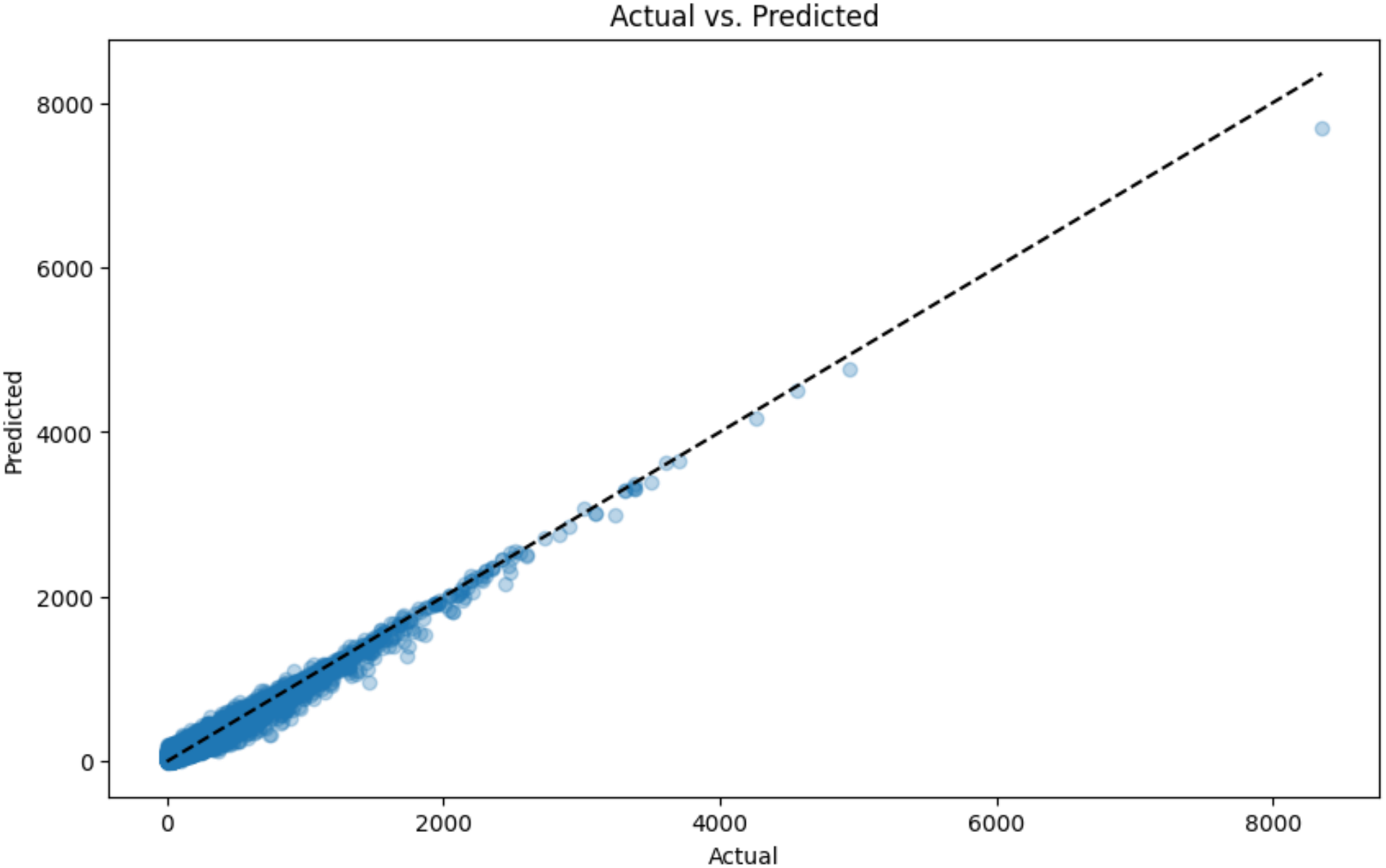
Actual vs. Predicted Plot for Length of Stay. Values are in hours.

**Figure 3:**
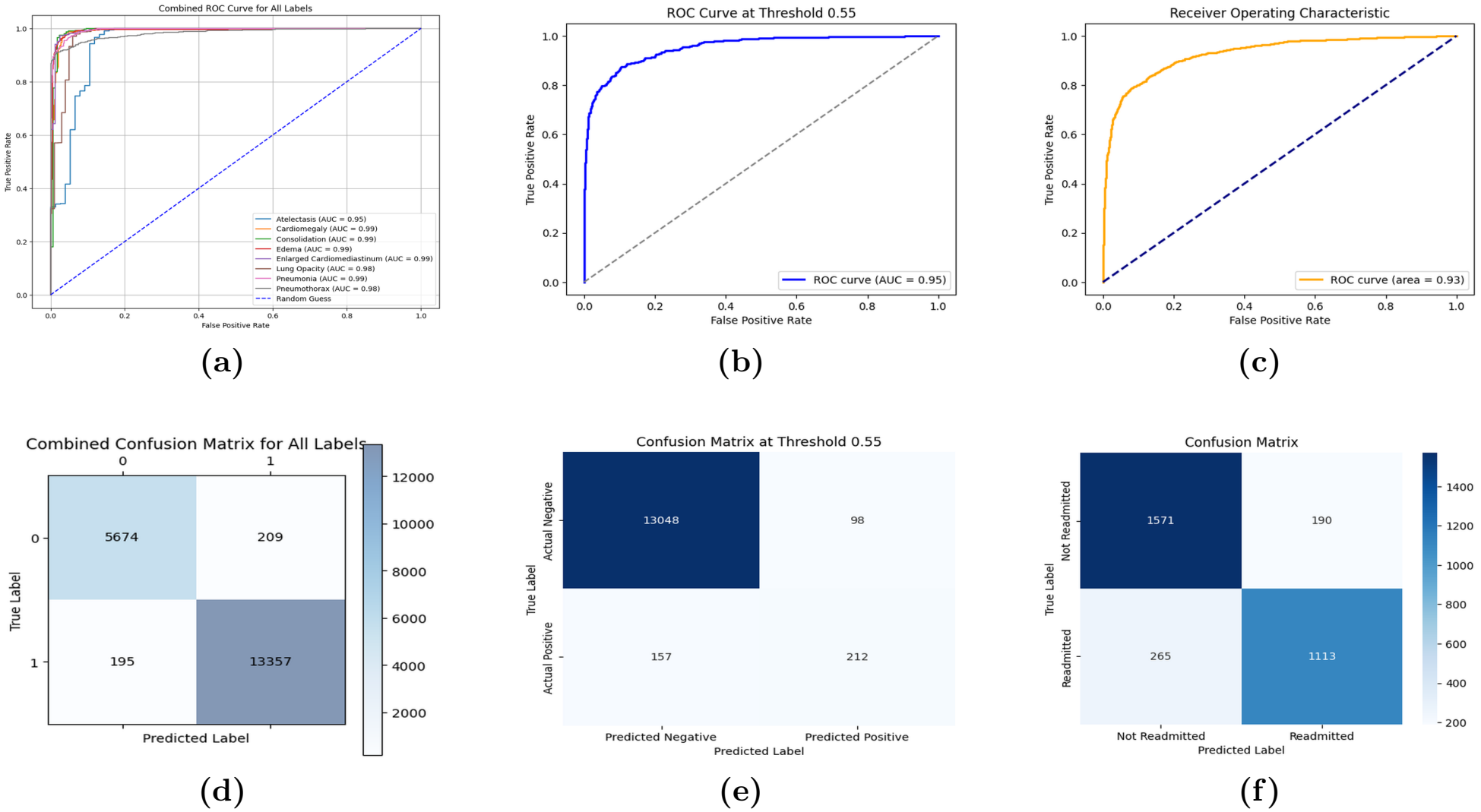
(a) ROC Curves of all the disease labels in disease diagnosis prediction. (b) ROC Curve for the 48-Hour mortality rate prediction. (c) ROC Curve for Hospital readmission task. (d) Combined Confusion Matrix of all the labels. (e) Confusion Matrix of 48-Hour Mortality rate. (f) Confusion Matrix for Hospital Readmission task.

**Table 3:** Results for the Multi-Class Disease Diagnosis.

| **Model** | **Disease Label** | AUC | F1 Score | Precision | Recall |
|---|---|---|---|---|---|
| **Disease Diagnosis** | Atelectasis | 0.95 | 0.99 | 0.99 | 1.00 |
|  | Cardiomegaly | 0.99 | 0.98 | 0.97 | 0.99 |
|  | Consolidation | 0.99 | 0.98 | 0.98 | 0.99 |
|  | Edema | 0.99 | 0.97 | 0.97 | 0.97 |
|  | Enlarged Cardiomediastinum | 0.99 | 0.98 | 0.97 | 0.99 |
|  | Lung Opacity | 0.97 | 0.99 | 0.99 | 1.00 |
|  | Pneumonia | 0.99 | 0.96 | 0.96 | 0.96 |
|  | Pneumothorax | 0.98 | 0.92 | 0.99 | 0.87 |

Similarly, the hospital readmission model attained an AUC of 0.93, as illustrated in Fig. 3(c). Its confusion matrix (Fig. 3(f)) displayed 1,571 true negatives, 1,113 true positives, 190 false positives, and 265 false negatives. For length of stay predictions, the actual vs. predicted plot (Fig. 2) demonstrated a strong alignment along the diagonal, indicating well-calibrated predictions. In the disease diagnosis task, Fig. 3(a) highlights high AUC values across all labels, including 0.99 for cardiomegaly and pneumonia, and 0.95 for atelectasis. The combined confusion matrix (Fig. 3(d)) across all disease labels revealed 13,357 true positives and 5,674 true negatives. The diagnosis results should be read alongside the caveats set out in Section 6.1, in particular the automated provenance of the MIMIC-CXR pathology labels.

## 5 Discussion

This study presents a Clinical Decision Support System (CDSS) that combines neural-network-derived multimodal embeddings with gradient-boosted (XGBoost) models to improve clinical predictions and decision-making. The CDSS leverages multiple data sources including demographic, clinical notes, radiology images, and time series data to achieve high performance on several EHR tasks including 48h mortality, length of stay, readmission, and multiple disease diagnosis.

The performance of the predictive models was strong; the mortality prediction model reached an AUC of 0.95, indicating that high-risk patients can be identified at an early stage. Its recall of 0.57, however, shows that a substantial share of deaths was still missed at the chosen threshold. In the same manner, the disease diagnosis pipeline yielded an AUC of over 0.95 for most conditions, such as atelectasis, cardiomegaly, and pneumonia. In regression-based tasks, such as length of stay estimation, the system had an R^2^ of 0.97, which suggests that the system is useful for generating accurate and timely information required for resource allocation. These results further support the use of multimodal embedding, which considers complex dependencies between structured and unstructured data to provide a holistic approach.

Class imbalance, a common problem in clinical datasets, was addressed through XGBoost class-weighting parameters for the mortality and readmission tasks and through the Synthetic Minority Over-sampling Technique (SMOTE) for the under-represented disease labels, which aims to improve the reliability of predictions for less frequent outcomes. The enhancement of the system using Retrieval-Augmented Generation (RAG) provided input of case studies and literature from PubMed based on the predicted labels of diseases. This increases the value of the recommendations provided by the tool and makes them more consistent with the existing clinical practice guidelines and knowledge.

The system architecture was further enriched by the use of graph database (GraphDB) to improve the efficiency of data search and context relevance for the structured data such as demographics and clinical notes. Through the development of conversational interface using Chainlit, the usability of the system was enhanced in a way that clinicians could input queries in natural language to the system. This interface well preserved the query context and provided easy access to the insights; this made the tool to be better integrated into clinical practice.

The responses generated by the system, as demonstrated in Fig. 4 and Fig. 5, highlight its capability to provide actionable and contextually relevant insights for clinicians. In Fig. 4, the system effectively summarizes the patient’s current medications, distinguishing between treatments continued from admission and those initiated at discharge. Additionally, it identifies key changes, such as the reintroduction of prednisone for adrenal suppression, while noting its exclusion from discharge medications. This detailed and structured overview supports clinicians in ensuring continuity of care, verifying the accuracy of prescriptions, and assessing potential risks, such as drug interactions or omissions, without manually parsing through extensive medical records.

**Figure 4:**
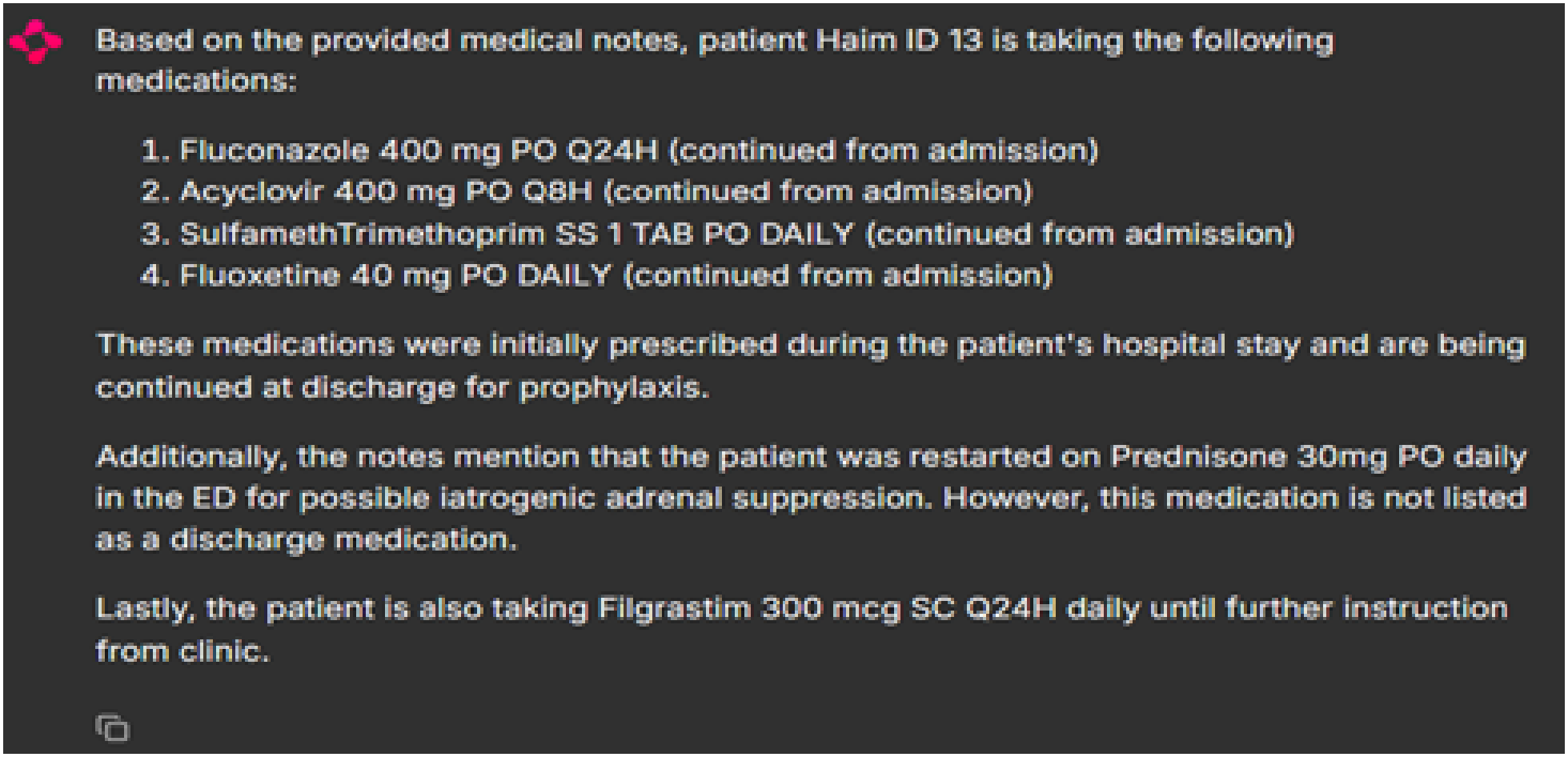
Case Study of HAIM ID 13 about medications from notes.

**Figure 5:**
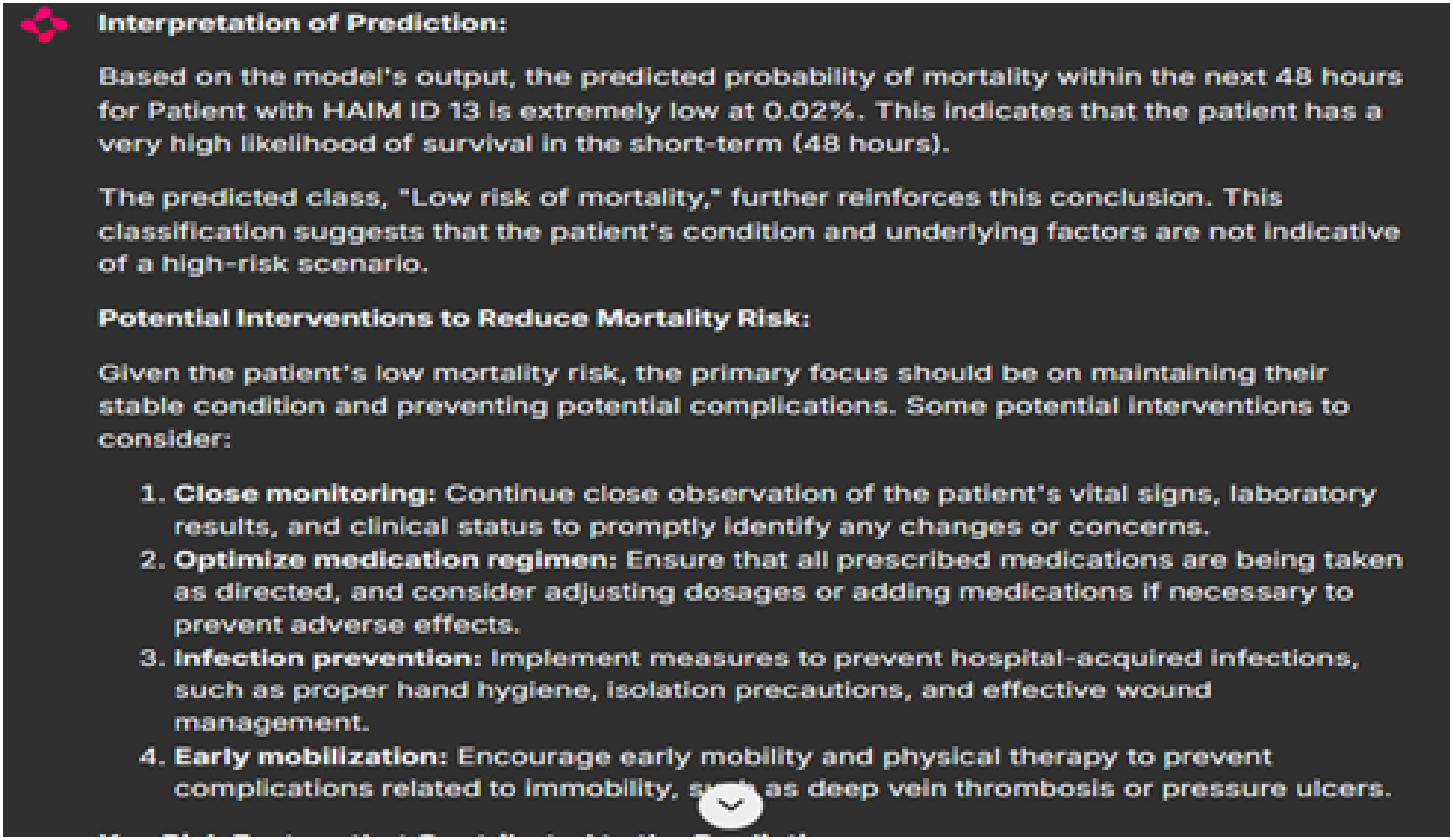
Case Study of HAIM ID 13 for 48-hour mortality prediction.

Similarly, Fig. 5 illustrates the system’s ability to interpret predictive model outputs in a clinically meaningful way. The response provides not only the predicted low mortality risk of 0.02 percent for the next 48 hours but also contextual recommendations for maintaining patient stability. These recommendations include actionable interventions such as close monitoring, optimizing medication regimens, infection prevention, and encouraging early mobilization. This synthesis of quantitative predictions with tailored strategies ensures clinicians receive both data-driven insights and practical guidance, enabling them to take proactive measures to improve patient outcomes.

By integrating predictive outputs with retrieval-augmented generation, the system is intended to reduce cognitive burden on clinicians while maintaining interpretability and clinical relevance. This approach bridges the gap between raw data analysis and actionable decision-making, offering personalized, evidence-backed recommendations. Furthermore, the dynamic retrieval of up-to-date case studies and medical literature ensures that the system remains aligned with the latest clinical practices, enhancing its real-world applicability and reliability in supporting healthcare providers.

However, the study has some limitations that cannot be overlooked even in view of the results presented above. The system was tested on the MIMIC-IV dataset, which, although rich, contains data from a single healthcare setting. Future work will include validation of the system for various datasets and in different clinical contexts. Furthermore, although the experiment showed that multimodal embeddings are very promising, further research needs to be conducted in the field of optimizing the computational complexity of the system that processes a large amount of data.

This work fills the gap between the state of the art in AI techniques and the real-world clinical problems by providing a novel CDSS that can solve some of the most essential EHR problems. The system combines high predictive accuracy with evidence-based recommendations, which makes it a step toward the use of AI to enhance patient care.

### 5.1 Error Analysis

As reference-standard clinical summaries were unavailable for the MIMIC-IV case studies, standard automated metrics (BLEU, ROUGE) could not be applied. We therefore conducted a manual evaluation of eight representative case-study outputs spanning the demographics, clinical-notes, and prediction pipelines; two are shown in Fig. 4 and Fig. 5 as illustrative examples, and the remainder were evaluated but are omitted for space. The evaluation was performed by the first author.

#### Hallucination rate

Defined as the proportion of summaries containing at least one assertion not supported by the patient record or the retrieved PubMed evidence. One of the eight summaries contained an unsupported inference, giving a hallucination rate of 12.5%.

#### Retrieval precision

For the disease-diagnosis cases, three PubMed abstracts were retrieved per predicted disease label. Of the 24 abstracts evaluated, 20 were judged directly relevant to the corresponding condition, giving a retrieval precision of 83.3%.

#### Summary completeness

Assessed as the proportion of summaries capturing all key findings from the corresponding source records. Six of the eight summaries (75%) met this criterion.

These metrics come from a small manual sample assessed by a single evaluator, so they should be read as a preliminary indication of the LLM+RAG layer’s contribution to evidence grounding and summary completeness rather than as precise rates. A larger-scale evaluation with multiple independent raters is a priority for future work.

### 5.2 Architectural and Theoretical Insights

Beyond demonstrating feasibility, our system architecture (cf. Figure 1) yields three design principles with broader relevance for clinical-LLM integration:

1. **Evidence grounding to reduce hallucination**. By interposing a RAG layer that retrieves PubMed abstracts for case studies similar to the diagnosed diseases, or metadata about the patient via GraphDB, before feeding prompts to the LLM, we anchor generated summaries in retrieved evidence, which is intended to reduce unsupported “hallucinations.”
2. **Structured-data fusion for richer context**. GraphDB retrieval of patient demographics and time-series data is semantically combined by the LLM, producing narratives that a feature-importance list alone cannot provide.
3. **On-premise LLM for privacy-preserving inference**. Hosting the LLM locally (via Ollama) avoids external API calls, so patient data never leaves local hardware, in keeping with data-privacy constraints.

These insights go beyond engineering assembly by identifying *why* and *how* each module contributes to scientific goals such as hallucination mitigation, contextual richness, and clinical usability, instead of simply showing that the modules work together.

### 5.3 Component Contribution Analysis

Because XGBoost performs the prediction tasks independently of both the RAG and LLM components, predictive performance (AUC of 0.95 for mortality, *R*^2^ of 0.97 for LOS) does not depend on the addition of these two modules. Their contribution should therefore be judged on output quality rather than on predictive metrics. The RAG layer contributes evidence grounding, reflected in a retrieval precision of 83.3%: most retrieved PubMed abstracts pertained to the predicted clinical condition. The LLM layer contributes synthesis, turning raw predictions and retrieved information into narrative clinical text (Fig. 4, Fig. 5), with one of eight summaries containing an unsupported inference and six of eight capturing all key findings (Section 5.1). This is by design: the LLM is intended to improve the interpretability of predictions, not the predictions themselves. Because the three variants (XGBoost only, XGBoost with RAG, and the full system) were not run separately, this analysis describes each component’s role rather than measuring it; a quantitative ablation is listed as future work.

### 5.4 Scientific Impact of LLM Augmentation

Taken together, the component analysis and error analysis indicate that the LLM’s contribution is not predictive but interpretive: it transforms numeric model outputs and retrieved evidence into clinically coherent narratives. This frames the role of LLMs in CDSS not as predictors competing with established ML models, but as an interpretation layer between raw model output and clinical decision-making. This distinction is the central claim of our work.

## 6 Conclusion

In this research, we propose an enhanced Clinical Decision Support System, which is capable of using multimodal data integration and machine learning algorithms to solve some of the prevailing issues in the health domain including 48-hour mortality prediction, length of stay prediction, hospital readmission prediction, and multi-disease diagnosis. By incorporating combinations of diverse data modalities, such as demographic information, clinical notes, radiology images, and time series signals, the system forms rich multi-modal embeddings for optimum patient-specific diagnosis.

The innovation is further enhanced through the integration of the Large Language Model (LLM) through the help of LangChain framework which enables easy engagement of clinicians through conversational AI. Furthermore, we incorporate a Retrieval-Augmented Generation (RAG) module that takes data from PubMed to provide informative answers backed by evidence. Additionally, GraphDB improves the structured data search for demographics and clinical notes, producing coherently relevant data. In addition, to curb privacy considerations, the system uses local deployment of the services to meet the legal requirements of data protection. In summary, this study reaffirms the promise of AI-based, integrated, multimodal systems to redefine personalized health care by presenting a more structurally sound, privacy-protecting, and realistic solution.

In future work, several modifications are being proposed to enhance the system’s usefulness in clinical applications. First, working with clinicians to test the system in clinical settings will enhance the accuracy of the predictions and application of presented workflows. Second, including patient real-time monitoring data like vital signs and lab results will enrich the system’s response time and forecast accuracy, particularly in emergency medicine settings. In addition, broadening the scope of the models to make predictions not only about more common diseases but also about rare and often unnoticed diseases through the use of transfer learning and specific data augmentation relevant to the field of medicine will extend to diagnose more diseases. Hence, addressing these advancements will change the current CDSS into a more valuable and real-time tool to facilitate patient care and clinical decision-making.

### 6.1 Limitations and Future Work

Three caveats apply specifically to the multi-disease diagnosis results. First, the pathology labels in MIMIC-CXR are generated automatically from the corresponding radiology reports rather than by independent clinical adjudication; because the text modality of the HAIM embeddings may carry signal derived from those same reports, performance on these labels should be read as optimistic. Second, for each disease the cohort was restricted to records carrying an explicit binary label, so uncertain and unlabelled cases—generally the harder ones—were excluded by construction. Third, the per-disease class balance is not recoverable from the lost pipeline code, so the reported threshold-based metrics cannot be independently reconciled against the corresponding AUC values. The mortality and readmission results, which use a patient-level split and are reported with their full confusion matrices, are not subject to the first two of these caveats.

Although our proof-of-concept demonstrates feasibility and initial benefits, rigorous validation and generalization remain for future study. In particular, we will:

- **Quantitative ablation studies**. We will re-download HAIM embeddings and retrain an XGBoost-only baseline to quantify each module’s impact on performance and interpretability.
- **Verification of the diagnosis pipeline**. For the multi-disease classification task, the ordering of SMOTE relative to the cross-validation folds cannot be reconstructed from the lost pipeline code. Re-implementation will confirm that oversampling was confined to the training folds.
- **Hallucination benchmarking**. We will quantify unsupported statement rates with and without the RAG layer using manually annotated test cases.
- **User study for cognitive burden**. We will conduct a clinician survey to measure time savings and mental-effort reduction when using evidence-anchored summaries versus raw outputs.
- **Generalizability tests**. We will evaluate our pipeline on external clinical datasets (e.g., eICU) to assess robustness.
- **Fine-tuning studies**. While prompt engineering delivered strong preliminary results, future work will fine-tune the LLM on MIMIC-IV notes to quantitatively assess gains in summary accuracy and interpretability.

## Declarations

### Ethics approval and consent to participate

This study is a secondary analysis of the MIMIC-IV, MIMIC-CXR and HAIM datasets, which are publicly available, fully de-identified resources distributed through PhysioNet under credentialed access and a data use agreement. No new data were collected from human participants. Because the data are de-identified and were accessed under an existing data use agreement, institutional review board approval and individual patient consent were not required for this work.

### Data availability

The MIMIC-IV, MIMIC-IV Note and MIMIC-CXR databases are publicly available through PhysioNet under credentialed access and a data use agreement. The pre-computed multimodal HAIM embeddings used for all prediction tasks in this study are likewise publicly available through PhysioNet [9]. As stated in Section 3, the original pipeline code and tuning logs were lost during a system migration and are not available.

### Author contributions

K.F. designed the study, implemented the system, performed the experiments and the evaluation, and wrote the manuscript. H.A. and A.R.K. contributed to the methodology and reviewed the manuscript. H.C.K. supervised the work and reviewed the manuscript. All authors read and approved the final manuscript.

## Appendix

see Table 4

**Table 4:**
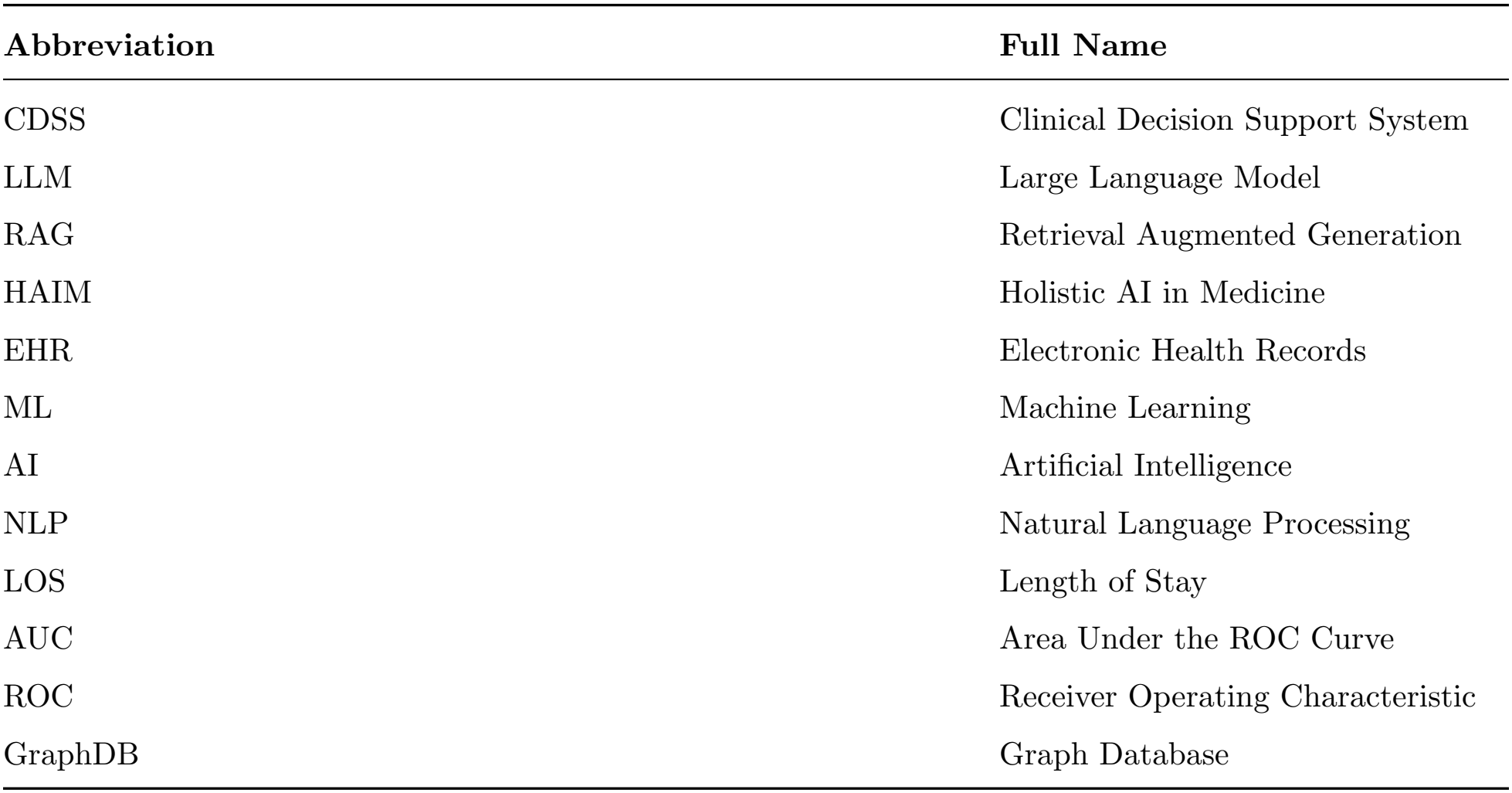
A list of abbreviations.

| **Abbreviation** | **Full Name** |
|---|---|
| CDSS | Clinical Decision Support System |
| LLM | Large Language Model |
| RAG | Retrieval Augmented Generation |
| HAIM | Holistic AI in Medicine |
| EHR | Electronic Health Records |
| ML | Machine Learning |
| AI | Artificial Intelligence |
| NLP | Natural Language Processing |
| LOS | Length of Stay |
| AUC | Area Under the ROC Curve |
| ROC | Receiver Operating Characteristic |
| GraphDB | Graph Database |

